# Long-term Outcomes of New Yorkers with COVID-19 Study: Prevalence and functional outcomes of long COVID in a probability-based cohort of New York City residents

**DOI:** 10.64898/2026.12.24.26371434

**Authors:** Amanda Lans, Samuel E. Packard, Jannae Parrott

## Abstract

**Background:** Long COVID is public health concern due to its potential physical, mental, social, and economic health outcomes. Longitudinal, population-representative data the burden of illness in New York City are limited.

**Methods:** The Long-term Outcomes of New Yorkers with COVID-19 study is a probability-based cohort of NYC adults with prior COVID-19 infection. The baseline survey (May–June 2024) measured long COVID defined as new or worsening symptoms < 3 months, symptom domains, mental health, and disability. We used weighted univariate, bivariate, and multivariable regression estimates to characterize the prevalence and symptom profiles of long COVID by sociodemographic and clinical characteristics and assess associations with depression (PHQ-2), anxiety (GAD-2), and disability (WHODAS-2).

**Results:** Based on 9,840 baseline survey completions, 28.4% of adults with prior COVID-19 ever experienced long COVID, and prevalence varied by gender, race/ethnicity, socio-economic status, and health history. Most reported moderate illness severity, with symptoms observed across multiple domains. Moderate and severe long COVID were associated with 1.4 – 3.5 times higher depression, anxiety, and disability after covariate adjustment.

**Discussion:** Long COVID is common, multisystemic, and unevenly distributed across NYC with more severe illness associated with disability and adverse mental health. Baseline findings provide a benchmark for longitudinal monitoring.

## 1. Introduction

Long COVID, defined as new onset, persistent, or worsening symptoms following acute SARS-CoV-2 infection, has emerged as a substantial public health concern with implications for population health surveillance, health care delivery, and disability burden. Key components of long COVID include minimum symptom duration of three months, potential for relapsing and remitting courses, multisystem manifestations, and health equity considerations^1,2^.

Population-based studies indicate that a meaningful proportion of adults experience persistent symptoms, although estimates vary by case definition, survey mode, and timeframe [2–6]. In the United States, nationally representative survey data indicate that 8% of adults have ever experienced long COVID, around half of whom reported current symptoms in 2023^4^. Commonly reported long COVID symptoms include fatigue, cognitive difficulties, dyspnea, sleep disturbance, pain, and post-exertional symptom exacerbation, and long COVID has been linked to decrements in health-related quality of life and the ability to carry out daily activities ^4–9^.

New York City (NYC) experienced intense early transmission of SARS-CoV-2, with disproportionate morbidity and mortality among Black, Latino, immigrant, and low-income communities^10^. Many inequities observed during acute infection extend into the post-acute phase, including illness burden, access to care, and functional recovery^10^. Local surveillance data from NYC show that the overall prevalence of long COVID increased from 2021 – 2023, characterized by heterogeneous post-acute symptoms with significant functional impairment and sociodemographic disparities^11^. The adaptation of traditional surveillance approaches to Long COVID has presented limitations for characterizing the burden and trajectory of the condition in NYC; local cross-sectional surveys lack detailed data on symptom severity and domain-specific illness burden, while studies designed to more fully characterize the physiology of long COVID tend to recruit from clinical settings, yielding neither population-representative nor NYC-specific estimates.

To address these gaps, a population-representative longitudinal survey was designed to characterize the burden of long COVID across the sociodemographic diversity of NYC and track trajectories of illness and recovery over time. The Long-term Outcomes of New Yorkers with COVID-19 (LONCOVID) study is a prospective cohort drawn from a probability-based survey panel designed to represent the diverse adult population of NYC^12^. The baseline survey was developed to produce a population-representative prevalence estimate for long COVID and characterize symptoms, severity, and functional limitations using multidomain symptom batteries and validated measures. Three follow-up surveys were implemented to collect data on trajectories of illness and recovery.

In this paper, we describe the design of the LONCOVID Study and report findings from the baseline survey as a benchmark for ongoing monitoring of symptom trajectories, recovery, and longer-term health and social outcomes. Our objectives were to: (1) estimate the prevalence of mild, moderate, and severe long COVID by sociodemographic and clinical characteristics; (2) summarize the symptomatology of long COVID; and (3) describe functional impacts associated with long COVID across severity levels.

## 2. Methods

### 2.1 Population and Study Design

The LONCOVID study consists of a baseline survey and three follow-up surveys fielded at approximately six-month intervals between May 2024 and March 2026. Participants were recruited from the NYC Health Panel, a probability-based survey panel representative of adult NYC residents^12^. From May – June 2024, panelists enrolled in the NYC Health Panel were invited by mail, email, and/or text message to access an eligibility screener for the baseline survey, available online or by computer-assisted telephone interview in five languages: English, Spanish, Russian, Traditional Chinese, and Simplified Chinese. Eligibility criteria included age 18 or older, current residence in NYC and self-reported prior COVID-19 infection. Those who screened eligible were given information about the study and prompted to provide informed consent to proceed with the survey. Responses were considered complete if the participant reached the end of the survey and met standardized data quality criteria; partial completes, duplicate records, and “speeders” were removed. Participants who completed the survey were provided a $20 incentive. Participants who completed the baseline survey, consented to follow-up, and did not withdraw from the study received invitations to all three follow-up surveys.

Each baseline and follow-up survey consisted of a core question module and survey-specific question modules. The core module was repeated across all four surveys and included history of COVID-19 vaccination and SARS-CoV-2 infections, long COVID symptoms and diagnosis, activity limitations, and screening for probable depression and anxiety. Survey-specific modules differed across surveys to include a broader set of questions domains including health status, access and utilization of healthcare services, social determinants of health, and economic circumstances. Survey content was developed in consultation with a Patient and Community Advisory Committee consisting of representatives from patient advocacy groups and community-based organizations. Survey domains included in the baseline survey are summarized in Supplemental Figure S-1.

### 2.3 Measures

#### Long COVID case definition

Based on criteria from the National Academies of Science, Engineering, and Medicine (NASEM)^1^, long COVID was defined as endorsing either or both of the following questions: “Have you experienced any new symptoms lasting 3 months or longer that you did not have prior to COVID-19?”; and “Did you have any symptoms or health problems before you first got COVID-19, that got noticeably worse after COVID-19 for 3 or more months?”. Long COVID severity was defined by the question “Overall, how much have these long-term symptoms reduced your ability to carry out day-to-day activities compared with the time before you had COVID-19?” with response options “Not at all”, “A little”, and “A lot” corresponding to mild, moderate, and severe long COVID, respectively.

#### Long COVID symptoms

Participants who endorsed long COVID self-reported symptoms across six domains: cardiopulmonary, neurological, musculoskeletal, gastrointestinal, psychiatric, and general. For each domain, the respondent was asked “You mentioned experiencing new or worsening symptoms after having COVID-19. Did these include any of the following? Select all that apply.” Each domain included 4 - 6 symptoms; for each symptom endorsed, the participant was asked to rate the frequency and severity of the symptom on a five-point scale when it was at its worst.

#### Mental health and activity limitation

Probable depression and anxiety were measured with the 2-item versions of the Patient Health Questionnaire (PHQ-2) and Generalized Anxiety Disorder (GAD-2) screening instruments, based on a cutoff of three points^13,14^. Activity limitations were measured using the 12-item version of the World Health Organization Disability Assessment Schedule 2.0 (WHODAS-2), a general measure of functioning and disability, with a total score ranging from 0 (no disability) to 48 (full disability)^15^.

#### Socio-demographic and health history

Self-reported socio-demographic characteristics included age, gender identity, race, ethnicity, educational attainment, employment status, marital status, and health insurance status. Neighborhood poverty was defined by the proportion of households in the respondent’s ZIP code below the federal poverty level according to the 2016 – 2020 American Community Survey. Self-reported indicators of health history included number of COVID-19 infections, year of first infection, number of COVID-19 vaccines, number of pre-existing chronic conditions (self-reported diagnosis of diabetes, hypertension, chronic lung disease, cardiovascular disease, cancer, chronic kidney disease, chronic liver disease, neurological disease, mood disorder, or immunodeficiency) and pre-existing disability (difficulty with hearing, vision, cognition, mobility, self-care, and/or independent living)^16^.

### 2.4 Statistical analysis

We first described the socio-demographic and clinical characteristics of the overall study sample using unweighted counts and weighted percentages with Chi-square tests to assess differences between participants who did and did not consent to longitudinal follow-up. Consistent with study objectives, we then conducted three sets of analyses. First, we estimated the weighted prevalence of mild, moderate, and severe long COVID stratified by socio-demographic and clinical characteristics. Second, we summarized the weighted univariate prevalence and severity of individual symptoms among respondents with long COVID and weighted correlation between symptoms using Kendall’s tau. Third, to describe the functional outcomes associated with long COVID, we estimated the weighted prevalence of probable depression and anxiety and mean WHODAS-2 scores by severity of long COVID, with significant differences assessed by linear contrast t-tests. To adjust for potential confounding in the association between long COVID and functional outcomes, we fit survey-weighted regression models adjusted for three sets of covariates: socio-demographic (age, gender, race/ethnicity, educational attainment, neighborhood poverty), COVID-19 history (number of infections, year of first infection, vaccination status at enrollment), and health conditions (pre-existing chronic comorbidities, pre-existing disability).

Estimates were calculated using non-missing responses and weighted to the target population of adult NYC residents with COVID-19 per the NYC Health Department’s 2023 Community Health Survey, estimated at 4.3 million adults. Demographic data used in weighting included borough, age group, sex, race/ethnicity, educational attainment, and children in household. Statistical analyses were performed in SAS 9.4 (SAS Institute Inc., Cary, NC, US), SAS-callable SUDAAN version 11.0.4 (RTI International, Research Triangle Park, NC), and R version 4.3.2. This study was approved by the NYC Department of Health and Mental Hygiene Institutional Review Board (Protocol #24-007).

## 3. Results

### 3.1 Study Sample

A total of 9,840 participants completed the survey (Figure 1), with over-representation of older adults, women, married or divorced adults, people with higher educational attainment, people on Medicare/Medicaid, people in higher poverty neighborhoods, residents of The Bronx, and unvaccinated adults (Table 1). At eligibility screening, 83% reported a positive PCR test or rapid antigen test, 7% reported a positive antibody test or physician diagnosis, and 10% reported “Some other reason” for suspected COVID-19 infection (Supplemental Table S-1). Overall, 9,191 (93.4%) of participants opted-in to the longitudinal cohort (Supplemental Table S-2); compared to those who did not consent, small but statistically significant differences were found by age, marital status, education, employment status, insurance status, year of first COVID-19 infection, pre-existing chronic conditions, and pre-existing disability.

**Table 1:**
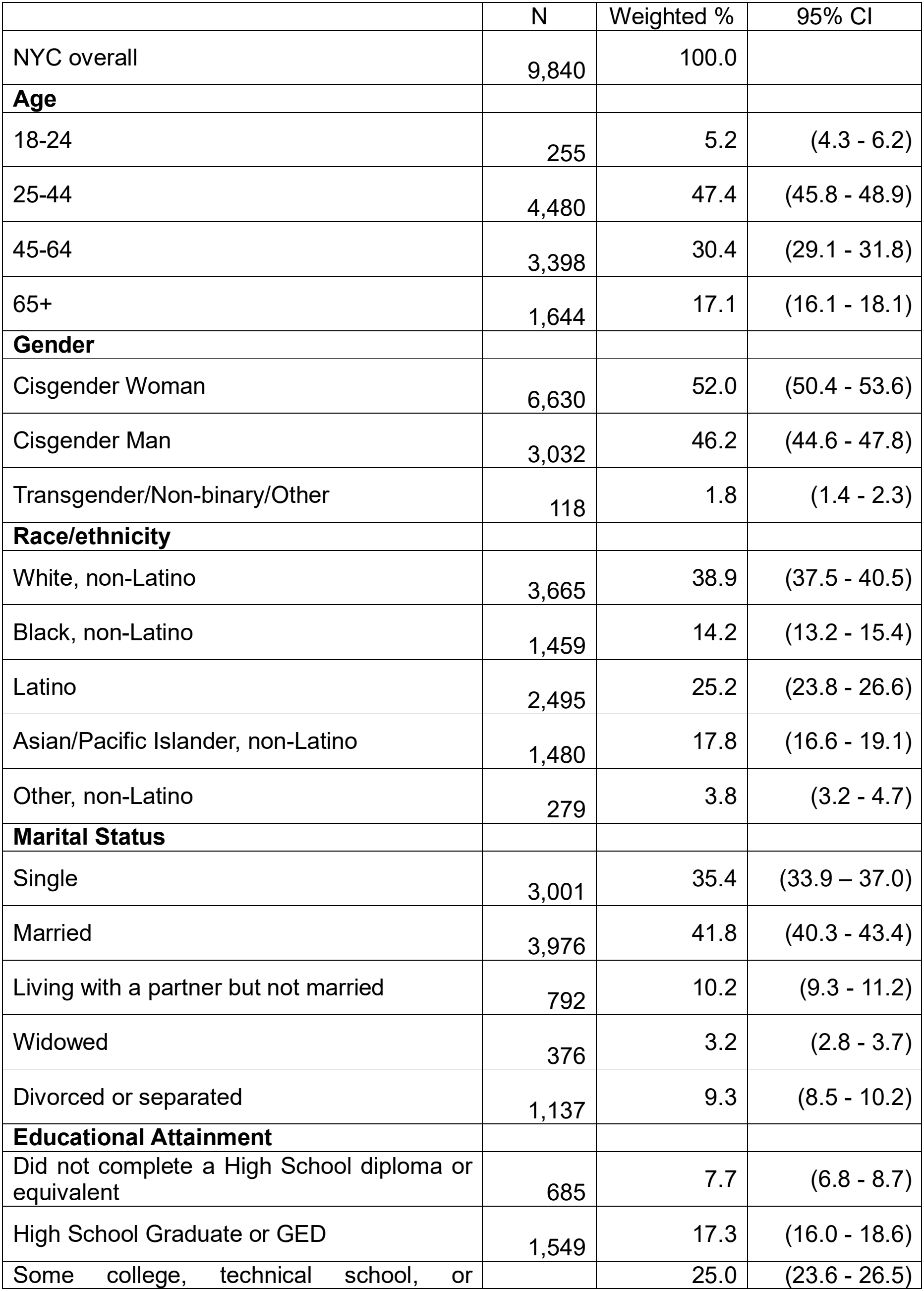
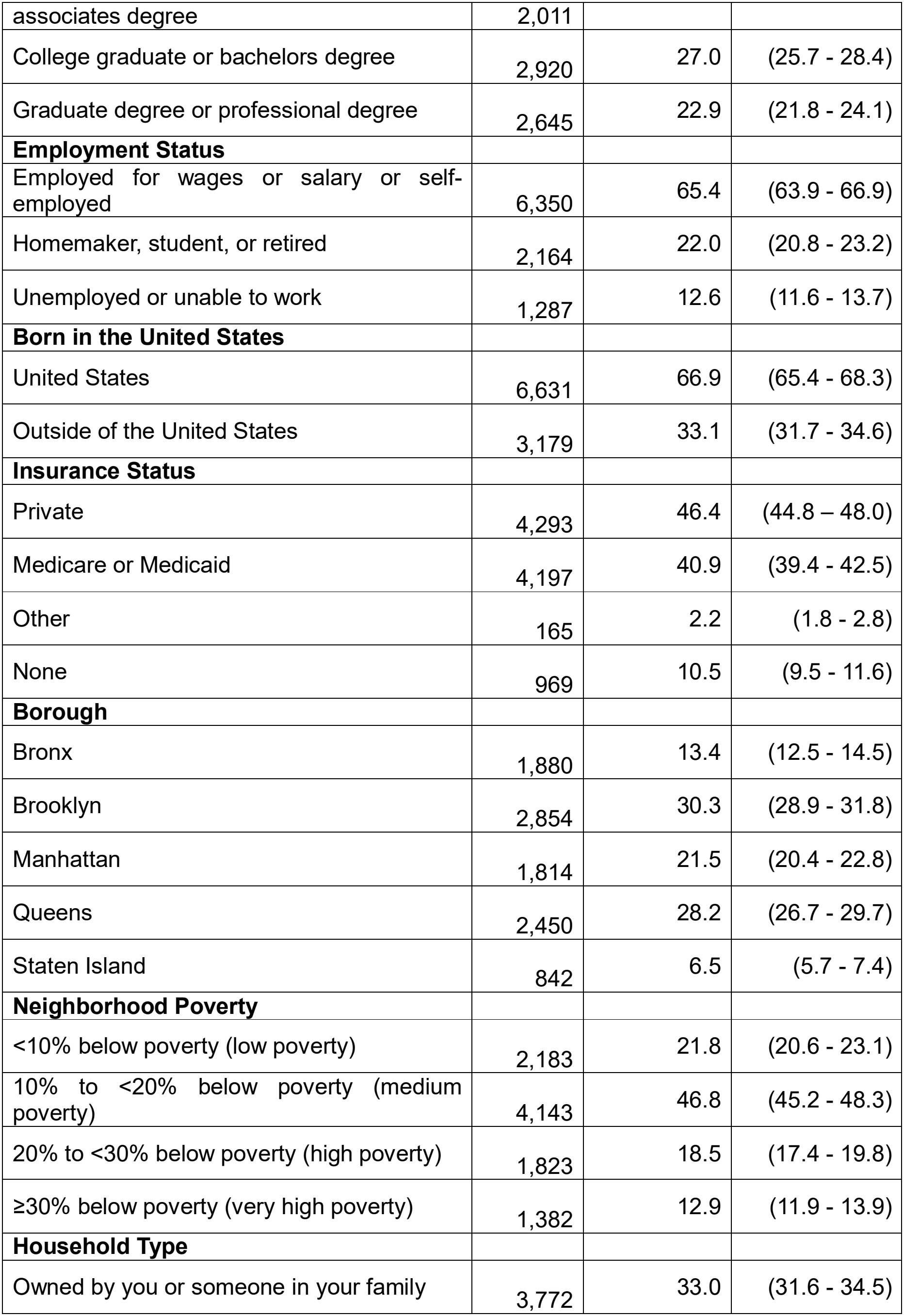
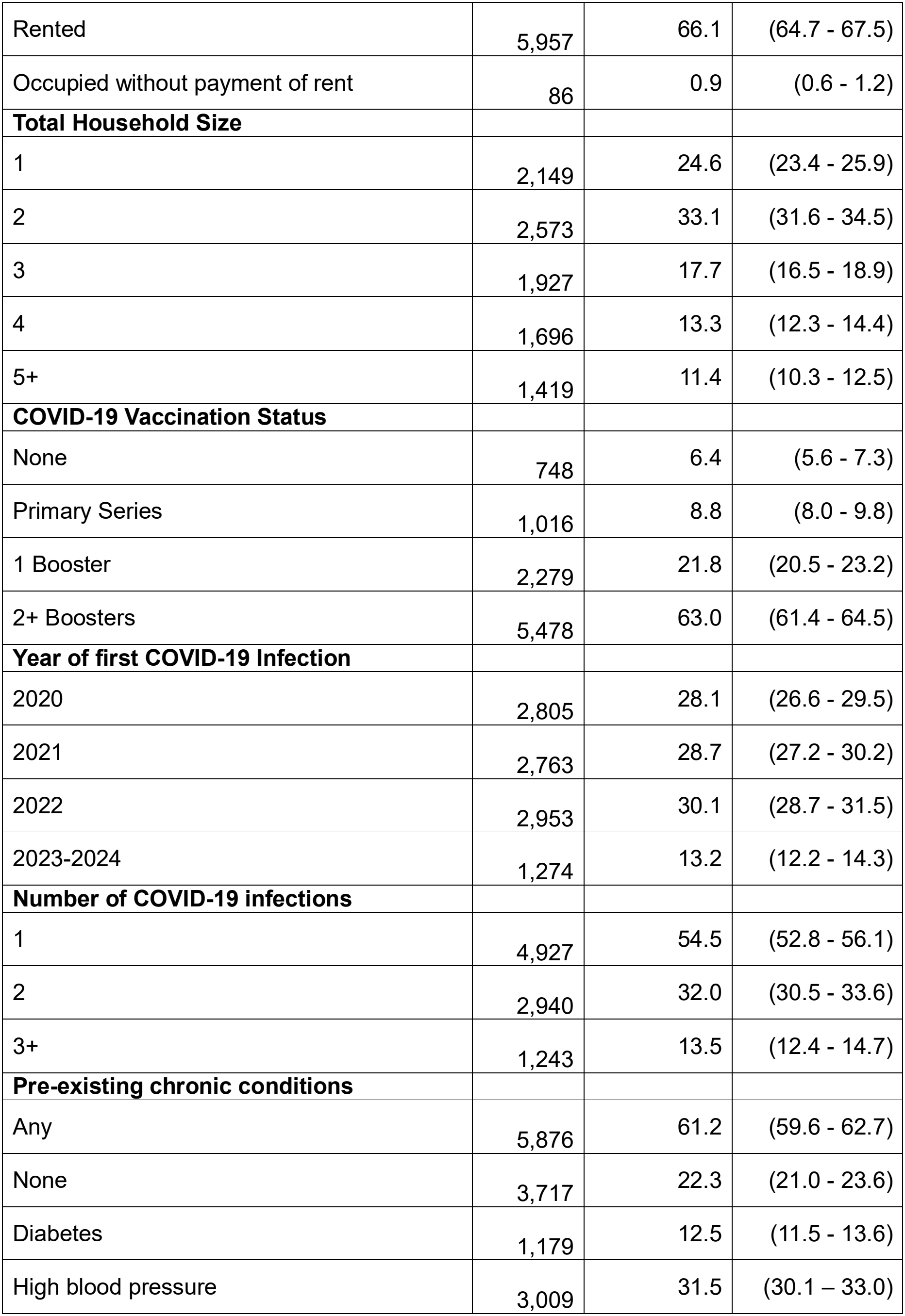
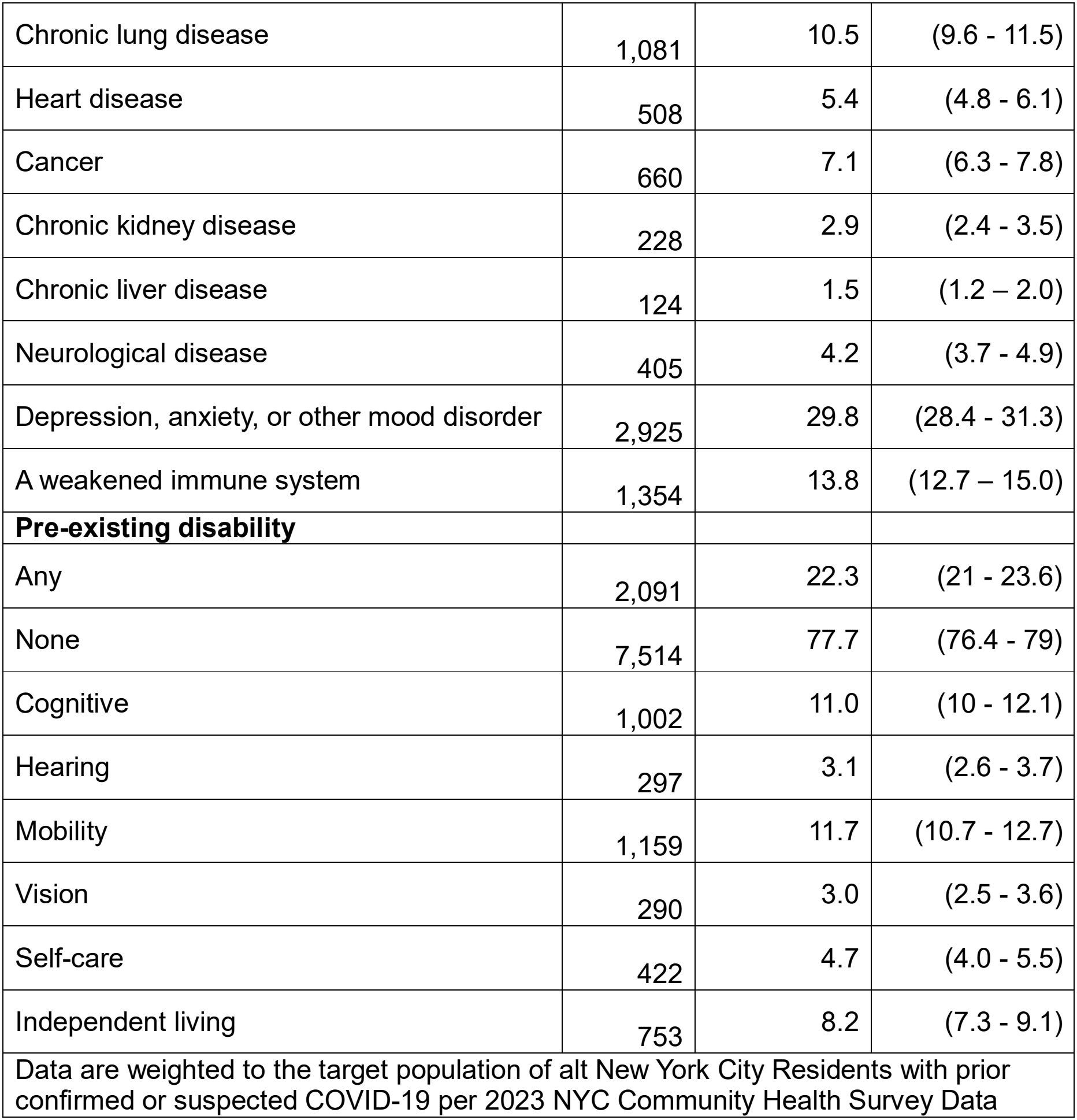
Selected Characteristics of Study Participants among adults with a history of COVID-19, New York City 2024.

**Figure 1:**
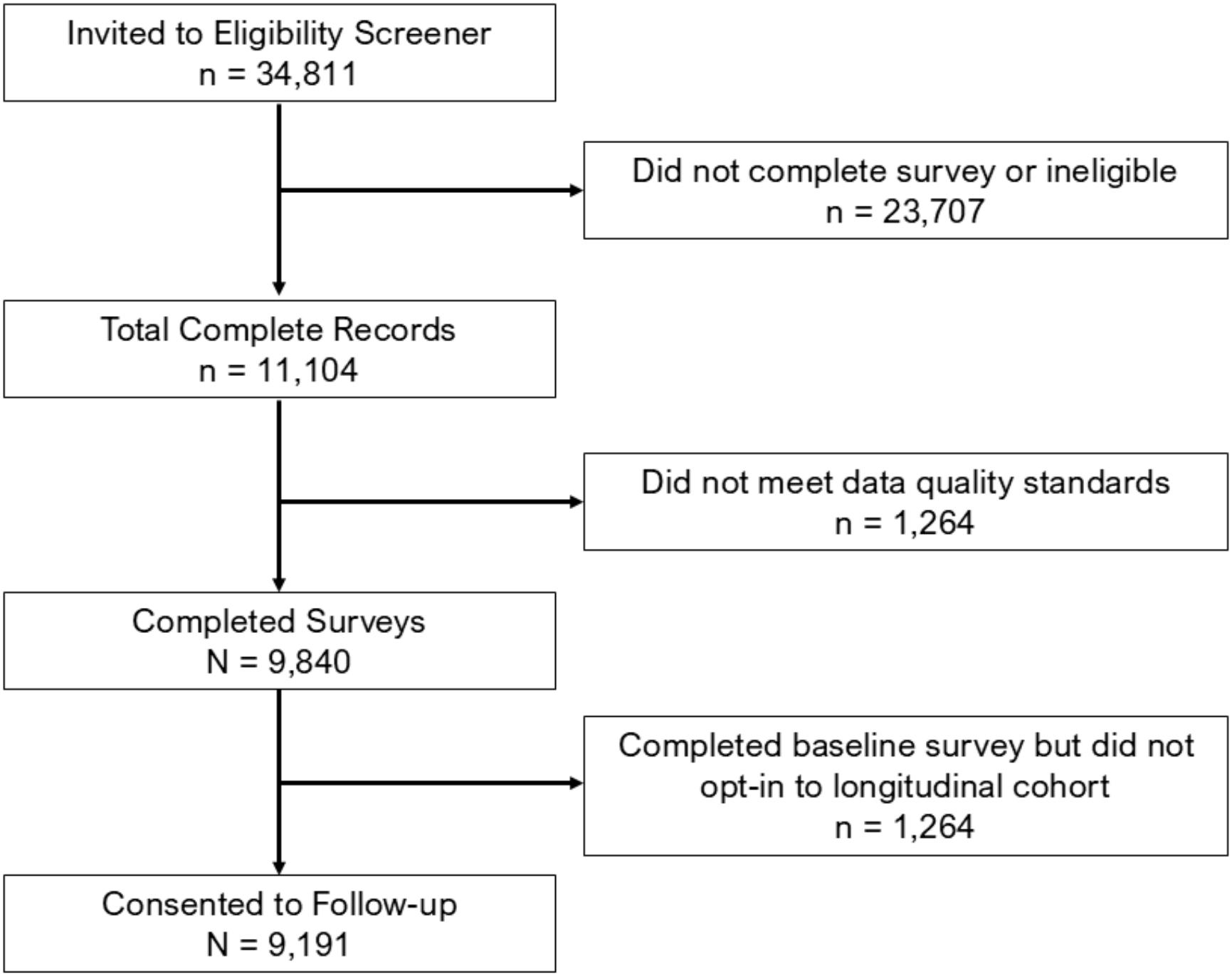
Recruitment and Selection for the Long-term Outcomes of New Yorkers with COVID-19 Study, New York City 2024

#### 3.2 Prevalence of Long COVID

Among adult NYC residents with prior COVID-19, 28.4% reported ever experiencing long COVID at any severity level (95% CI 26.9 – 29.8) as shown in Table 2; prevalence by severity was 5.5% mild (4.9 – 6.3), 17.4% moderate (16.2 – 18.6), and 5.4% severe (4.8 – 6.2). Higher prevalence was observed among adults aged 45-64, women and transgender, gender non-binary, or gender non-conforming adults compared to cisgender men, Black, Latino, and Other race/ethnicity groups compared to white, non-Latino adults, divorced or separated compared to married adults, unemployed adults, adults on public insurance compared to private insurance, people living in higher poverty neighborhoods, and all other boroughs compared to Manhattan. Among clinical characteristics, the prevalence of long COVID was higher among people infected earlier in the pandemic, multiple COVID-19 infections, and one or more pre-existing chronic condition or disability.

**Table 2:** Prevalence of Long COVID by selected characteristics among adults with a history of COVID-19, New York City, 2024.

|  | Mild |  | Moderate |  | Severe |  | Overall |  |  |
|  | % | 95%CI | % | 95%CI | % | 95%CI | % | 95%CI | p |
|---|---|---|---|---|---|---|---|---|---|
| Overall | 5.5 | (4.9 - 6.3) | 17.3 | (16.2 - 18.6) | 5.5 | (4.8 - 6.2) | 28.4 | 26.9 - 29.9 | - |
| Age |  |  |  |  |  |  |  |  |  |
| 18-24 | *2.5 | (1.0 - 6.3) | 16.2 | (10.2 - 24.8) | ^ | ^ | 21.5 | (14.7 - 30.5) | 0.089 |
| 25-44 | 5.5 | (4.4 - 6.7) | 18.4 | (16.5 - 20.4) | 4.8 | (3.8 - 6.0) | 28.7 | (26.5 - 31.0) | ref |
| 45-64 | 6.5 | (5.3 - 8.0) | 18.2 | (16.3 - 20.3) | 7.4 | (6.1 - 8.9) | 32.1 | (29.8 - 34.6) | 0.042 |
| 65+ | 4.9 | (3.8 - 6.4) | 13.0 | (11.1 - 15.2) | 4.7 | (3.6 - 6.2) | 22.7 | (20.2 - 25.3) | 0.001 |
| Gender |  |  |  |  |  |  |  |  |  |
| Cisgender Woman | 6.2 | (5.3 - 7.1) | 19.6 | (18.1 - 21.2) | 6.4 | (5.5 - 7.5) | 32.2 | (30.4 - 34.0) | < 0.001 |
| Cisgender Man | 5.0 | (3.9 - 6.3) | 14.4 | (12.6 - 16.5) | 4.4 | (3.4 - 5.6) | 23.8 | (21.5 - 26.2) | ref |
| Transgender/Non-binary/Other | ^ | ^ | *28.3 | (18.1 - 41.3) | *7.1 | (3.6 - 13.5) | *39.0 | (27.6 - 51.7) | 0.017 |
| Race/ethnicity |  |  |  |  |  |  |  |  |  |
| White, non-Latino | 5.0 | (4.1 - 6.1) | 14.3 | (12.6 - 16.1) | 4.7 | (3.7 - 5.9) | 24.0 | (21.9 - 26.2) | ref |
| Black, non-Latino | 6.4 | (4.7 - 8.7) | 18.9 | (15.9 - 22.3) | 6.1 | (4.5 - 8.2) | 31.4 | (27.7 - 35.3) | 0.001 |
| Latino | 6.6 | (5.1 - 8.5) | 20.7 | (18.2 - 23.5) | 7.1 | (5.6 - 8.9) | 34.4 | (31.3 - 37.6) | < 0.001 |
| Asian/Pacific Islander, non-Latino | 4.4 | (3.0 - 6.5) | 15.5 | (12.9 - 18.6) | 3.6 | (2.4 - 5.5) | 23.6 | (20.4 - 27.1) | 0.843 |
| Other, non-Latino | *6.2 | (3.1 - 12.1) | 26.1 | (17.7 - 36.7) | *5.5 | (2.8 - 10.7) | 37.9 | (28.5 - 48.2) | 0.007 |
| Marital Status |  |  |  |  |  |  |  |  |  |
| Single | 4.4 | (3.5 - 5.6) | 18.1 | (16.0 - 20.5) | 5.0 | (3.9 - 6.4) | 27.6 | (25.1 - 30.2) | 0.573 |
| Married | 5.9 | (4.8 - 7.2) | 15.8 | (14.1 - 17.7) | 4.9 | (3.9 - 6.2) | 26.6 | (24.5 - 28.9) | ref |
| Living with a partner but not married | 6.8 | (4.4 - 10.3) | 18.6 | (15.2 - 22.6) | 4.5 | (3.0 - 6.9) | 29.9 | (25.6 - 34.6) | 0.204 |
| Widowed | 7.9 | (4.7 - 13.1) | 15.2 | (11.1 - 20.5) | 8.9 | (5.9 - 13.3) | 32.0 | (26.1 - 38.7) | 0.115 |
| Divorced or separated | 5.7 | (3.8 - 8.5) | 20.7 | (16.9 - 25.0) | 9.8 | (7.6 - 12.6) | 36.2 | (31.8 - 40.9) | < 0.001 |
| Education |  |  |  |  |  |  |  |  |  |
| High school or less | 6.3 | (4.7 - 8.2) | 16.9 | (14.5 - 19.6) | 6.6 | (5.1 - 8.4) | 29.7 | (26.7 - 33.0) | ref |
| Some college or more | 5.3 | (4.6 - 6.1) | 17.4 | (16.0 - 18.8) | 5.1 | (4.4 - 6.0) | 27.8 | (26.3 - 29.4) | 0.289 |
| Employment Status |  |  |  |  |  |  |  |  |  |
| Employed or Self-employed | 5.7 | (4.9 - 6.7) | 17.5 | (16.0 - 19.1) | 4.3 | (3.6 - 5.2) | 27.6 | (25.9 - 29.4) | ref |
| Not Employed (Homemaker, Student, or Retired) | 5.7 | (4.5 - 7.3) | 14.2 | (12.1 - 16.5) | 6.2 | (4.8 - 8.0) | 26.2 | (23.5 - 29.1) | 0.401 |
| Not Employed (Unemployed) | 4.3 | (2.7 - 6.9) | 22.2 | (18.5 - 26.4) | 9.3 | (7.1 - 12.1) | 35.9 | (31.5 - 40.5) | 0.001 |
| Birth Country |  |  |  |  |  |  |  |  |  |
| United States | 5.8 | (5.0 - 6.8) | 16.9 | (15.5 - 18.4) | 5.0 | (4.2 - 5.9) | 27.7 | (26.0 - 29.4) | ref |
| Outside of the United States | 4.9 | (3.8 - 6.3) | 18.3 | (16.3 - 20.6) | 6.5 | (5.3 – 8.0) | 29.8 | (27.3 - 32.4) | 0.173 |
| Insurance Status |  |  |  |  |  |  |  |  |  |
| Private | 6.5 | (5.4 - 7.7) | 16.0 | (14.4 - 17.7) | 4.4 | (3.5 - 5.5) | 26.9 | (24.9 - 29.0) | ref |
| Medicare or Medicaid | 4.8 | (3.8 - 5.9) | 18.0 | (16.1 - 20.1) | 7.1 | (6.0 - 8.4) | 29.9 | (27.7 - 32.3) | 0.055 |
| Other | ^ | ^ | *9.6 | (5.2 - 17.1) | ^ | ^ | 18.3 | (10.9 - 29.1) | 0.07 |
| None | 5.0 | (3.3 - 7.6) | 22.9 | (18.5 - 27.9) | 4.5 | (2.7 - 7.2) | 32.4 | (27.5 - 37.7) | 0.049 |
| Borough |  |  |  |  |  |  |  |  |  |
| Bronx | 5.2 | (3.8 - 7.0) | 19.7 | (16.7 – 23.0) | 7.8 | (5.9 - 10.2) | 32.7 | (29.1 - 36.4) | < 0.001 |
| Brooklyn | 5.7 | (4.5 - 7.3) | 17.2 | (15.1 - 19.6) | 5.8 | (4.6 - 7.3) | 28.8 | (26.2 - 31.5) | 0.002 |
| Manhattan | 4.7 | (3.6 - 6.0) | 14.9 | (12.9 - 17.2) | 3.5 | (2.6 - 4.8) | 23.1 | (20.7 - 25.8) | ref |
| Queens | 5.7 | (4.3 - 7.4) | 17.8 | (15.5 - 20.3) | 5.5 | (4.2 - 7.3) | 29.0 | (26.1 - 32.0) | 0.003 |
| Staten Island | 8.0 | (5.1 - 12.2) | 19.5 | (14.0 - 26.4) | 5.1 | (2.9 - 8.8) | 32.7 | (26.4 - 39.7) | 0.009 |
| Neighborhood Poverty |  |  |  |  |  |  |  |  |  |
| <10% below poverty (low poverty) | 5.3 | (4.1 - 6.9) | 15.7 | (13.2 - 18.6) | 3.8 | (2.7 - 5.2) | 24.8 | (21.9 - 28.0) | ref |
| 10% to <20% below poverty (medium poverty) | 5.2 | (4.3 - 6.4) | 17.3 | (15.6 - 19.2) | 6.0 | (4.9 - 7.3) | 28.6 | (26.5 - 30.8) | 0.045 |
| 20% to <30% below poverty (high poverty) | 5.8 | (4.4 - 7.6) | 16.8 | (14.1 - 19.8) | 6.0 | (4.5 - 7.9) | 28.5 | (25.3 - 32.0) | 0.104 |
| ≥30% below poverty (very high poverty) | 6.8 | (4.8 - 9.6) | 20.6 | (17.4 - 24.2) | 6.1 | (4.5 - 8.2) | 33.5 | (29.6 - 37.6) | 0.001 |
| COVID-19 Vaccination Status |  |  |  |  |  |  |  |  |  |
| None | 4.6 | (2.7 - 7.7) | 16.0 | (11.8 - 21.3) | 9.7 | (6.4 - 14.4) | 30.3 | (24.6 - 36.6) | 0.645 |
| Primary Series | 6.8 | (4.6 - 9.9) | 18.0 | (14.5 - 22.2) | 7.3 | (4.8 - 10.9) | 32.1 | (27.3 - 37.3) | ref |
| 1 Booster | 5.0 | (3.7 - 6.7) | 18.7 | (16.3 - 21.5) | 4.6 | (3.5 - 6.0) | 28.3 | (25.4 - 31.4) | 0.202 |
| 2+ Boosters | 5.6 | (4.7 - 6.6) | 16.7 | (15.2 - 18.3) | 5.0 | (4.2 - 6.0) | 27.4 | (25.6 - 29.2) | 0.079 |
| Year of first COVID-19 Infection |  |  |  |  |  |  |  |  |  |
| 2020 | 7.2 | (5.8 - 8.9) | 20.3 | (18.0 - 22.8) | 7.7 | (6.3 - 9.3) | 35.2 | (32.4 - 38.1) | ref |
| 2021 | 5.2 | (4.0 - 6.7) | 18.2 | (15.9 - 20.9) | 6.1 | (4.7 - 7.8) | 29.5 | (26.7 - 32.4) | 0.006 |
| 2022 | 4.9 | (3.9 - 6.2) | 15.4 | (13.5 - 17.5) | 3.5 | (2.6 - 4.7) | 23.8 | (21.6 - 26.3) | < 0.001 |
| 2023-2024 | 4.6 | (3.0 - 7.0) | 14.0 | (11.2 - 17.3) | 4.0 | (2.6 - 6.0) | 22.5 | (19.1 - 26.4) | < 0.001 |
| Number of COVID-19 infections |  |  |  |  |  |  |  |  |  |
| 1 | 5.0 | (4.1 - 6.1) | 13.1 | (11.8 - 14.6) | 3.7 | (3.0 - 4.5) | 21.8 | (20.1 - 23.6) | ref |
| 2 | 6.2 | (5.0 - 7.7) | 18.3 | (16.0 - 20.8) | 5.8 | (4.5 - 7.4) | 30.3 | (27.6 - 33.2) | < 0.001 |
| 3+ | 7.0 | (5.0 - 9.7) | 30.8 | (26.7 - 35.3) | 11.9 | (9.2 - 15.2) | 49.7 | (45.2 - 54.3) | < 0.001 |
| Chronic conditions |  |  |  |  |  |  |  |  |  |
| 0 | 5.0 | (4.1 - 6.2) | 14.9 | (13.2 - 16.7) | 4.2 | (3.4 - 5.3) | 24.1 | (22.1 - 26.2) | ref |
| 1 | 6.6 | (5.3 - 8.1) | 17.8 | (15.6 - 20.1) | 5.6 | (4.3 - 7.1) | 29.9 | (27.3 - 32.6) | < 0.001 |
| 2+ | 5.6 | (4.2 - 7.3) | 22.4 | (19.7 - 25.3) | 7.9 | (6.3 - 9.9) | 35.9 | (32.8 - 39.1) | < 0.001 |
| Pre-existing disability |  |  |  |  |  |  |  |  |  |
| Any | 3.9 | (2.8 - 5.4) | 23.1 | (20.4 - 26.1) | 11.6 | (9.7 - 13.8) | 38.7 | (35.4 - 42.0) | ref |
| None | 6.0 | (5.2 - 6.9) | 15.9 | (14.5 - 17.3) | 3.6 | (3.0 - 4.4) | 25.5 | (23.9 - 27.1) | < 0.001 |

Data are weighted to the target population of adult New York City Residents with prior confirmed or suspected COVID-19 per 2023 NYC Community Health Survey Data
p-values represent between-group differences in the overall prevalence of long COVID assessed by linear contrast t-tests
\*Estimate should be interpreted with caution. Estimate’s Relative Standard Error (a measure of estimate precision) is greater than 30%, or the 95% Confidence Interval half - width is greater than 10 or the sample size is too small, making the estimate potentially unreliable.
^ Data are suppressed due to imprecise and unreliable estimates caused by wide 95% Confidence Interval and large Relative Standard Error

#### 3.3 Long COVID symptom domains and functional outcomes

Symptoms reported by respondents with long COVID are shown in Figure 2 and Supplemental Table S2. The prevalence of individual symptoms ranged from 11% (nausea) to 60% (fatigue), with the most frequently reported symptoms being fatigue (60%), problems with memory (50%), sleep difficulties (43%), difficulty concentrating (43%), anxiety (42%), feeling lightheaded upon standing (41%), muscle aches (40%), and shortness of breath (38%). The most common severity level reported for individual symptoms was moderate, ranging from 4.7% to 24.5%, followed by severe, ranging from 3.3% to 19.8%. Among adults with a history of long COVID, the median number of symptoms across any level of severity was 6.7 (IQR = 3.3 – 11.7), including 2 moderate symptoms (median = 2.1; IQR 0.6 – 4.5), and 1 – 2 severe or very severe symptoms (median = 1.5; IQR 0 – 5.1). The correlation between symptoms varied widely, ranging from τ = 0.06 to 0.70 (Supplemental Figure S-2).

**Figure 2:**
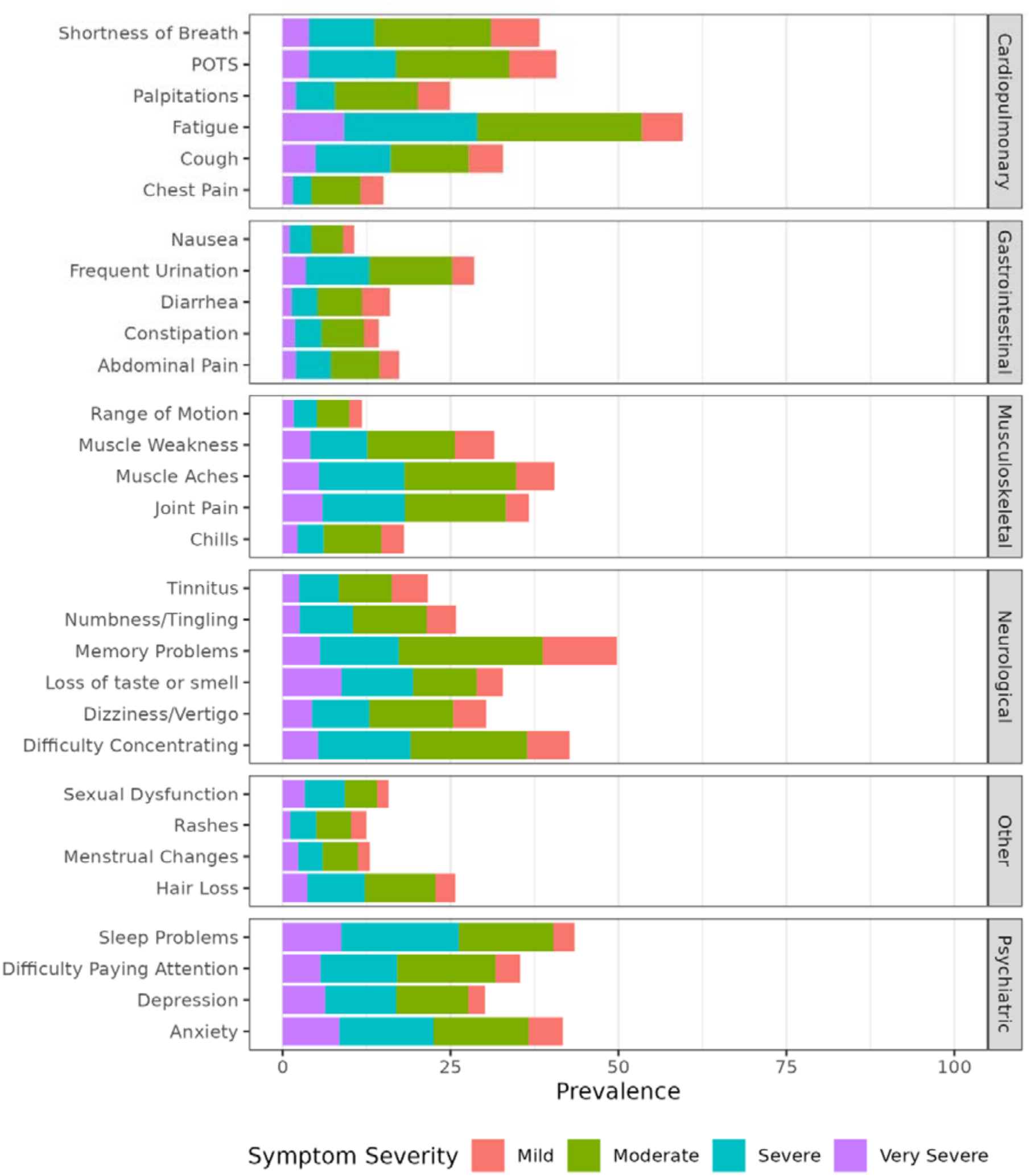
Distribution of symptoms by severity among adults with Long COVID, New York City 2024

Activity limitations and mental health co-morbidity were substantially higher among adults with moderate and severe long COVID compared to those with a history of no or mild long COVID, as shown in Table 3. Overall, the prevalence of probable depression and anxiety were 14.5% and 16.8%, respectively, comparable to reported rates in the general NYC adult population^17^. While the prevalence of anxiety and depression among adults with a history of mild long COVID were similar to adults with no history of long COVID, the prevalence of these outcomes was around twice as high in moderate long COVID and over three times as high in severe long COVID, affecting more than 4 in 10 adults with severe long COVID (41.7 %, 95% CI 35.2 – 48.5). Overall, mean WHODAS-2 global scores were 5.7 on a 0 – 48 scale with similar differences by severity of long COVID: no difference between no and mild long COVID, but substantially higher for moderate (9.3, 95% CI 8.5 – 10.0) and severe (17.5, 95% CI 15.9 – 19.0) long COVID. After covariate adjustment, these outcomes remained significantly associated with long COVID (Figure 3). Socio-demographic factors and history of COVID-19 accounted for small or negligible reductions in effect size, while adjustment for pre-existing chronic conditions and disability accounted for a more substantial reduction in effect size (Table S-4).

**Table 3:** Prevalence of Functional Outcomes by Severity of Long COVID.

|  | Anxiety |  |  | Depression |  |  | Disability |  |  |
| Long COVID Severity | % | 95%CI | p | % | 95%CI | p | Mean | 95%CI | p |
|---|---|---|---|---|---|---|---|---|---|
| Overall | 16.7 | 15.5 - 17.9 | - | 14.5 | 13.3 - 15.7 | - | 5.7 | 5.4 - 5.9 | - |
| None | 12.8 | 11.5 - 14.2 | ref | 11.4 | 13.3 - 15.7 | ref | 4.0 | 3.7 - 4.3 | ref |
| Mild | 11.0 | 7.6 - 15.5 | 0.388 | 7.4 | 4.8 - 11.2 | 0.022 | 4.1 | 3.2 - 5.0 | 0.858 |
| Moderate | 25.9 | 22.5 - 29.5 | < 0.001 | 21.0 | 17.9 - 24.4 | < 0.001 | 9.3 | 8.5 - 10.0 | < 0.001 |
| Severe | 44.0 | 37.5 - 50.8 | < 0.001 | 41.7 | 35.2 - 48.5 | < 0.001 | 17.5 | 15.9 - 19.0 | < 0.001 |

Data are weighted to the target population of adult New York City Residents with prior confirmed or suspected COVID-19 per 2023 NYC Community Health Survey Data.
p-values represent between-group differences assessed by linear contrast t-tests
Anxiety and Depression shown as prevalence based on score of 3 or greater on the GAD-2 and PHQ-2, respectively. Disability shown as mean WHODAS-2 global score.

**Figure 3:**
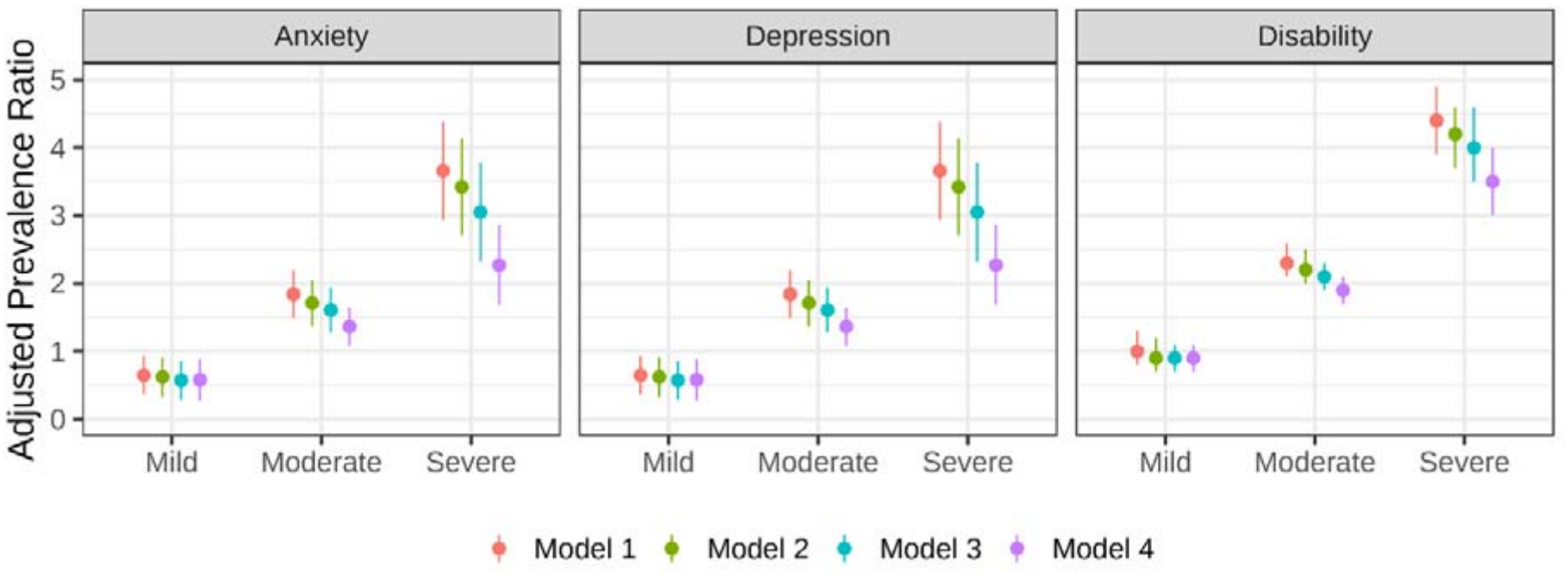
Association of long COVID severity with functional outcomes among adults with a history of COVID-19, New York City, 2024

## 4. Discussion

In this large, population-representative survey of adult NYC residents with prior COVID-19, we estimate that more than one in four New Yorkers ever experienced long COVID, most of whom experienced moderate illness severity. The prevalence of long COVID varied across sociodemographic groups, with higher prevalence among women and gender-diverse adults, Black and Latino adults, residents of higher-poverty neighborhoods, and individuals with multiple infections or pre-existing chronic conditions. Symptoms spanned multiple physiological domains, and greater illness severity was associated with disability and adverse mental health outcomes.

Our findings were consistent with the 2023 NYC Community Health Survey, in which 26.3% of adult NYC residents with prior COVID-19 ever experienced long COVID^11^, but higher than population-based national surveys. For example, our estimate of the proportion of adults with prior COVID-19 who ever experienced long COVID (28.4%) is approximately double the estimate from the 2024 National Health Interview Survey (13.7%). While this may be due to a combination of clinical and methodological heterogeneity between studies, geographic variation in previously published long COVID prevalence estimates within the same data source suggests that New York may not have higher prevalence than the national average^19,20^. Among national surveys, our estimates were more consistent with those fielded online, such as the Household Pulse Survey^21^. Regardless of the source of heterogeneity, differences in estimates across studies underscores the importance of longitudinal data collection in the same population over time.

The observed sociodemographic disparities are consistent with prior research. Higher prevalence among women is well documented, and other surveys have documented higher prevalence among transgender and gender non-conforming adults^22–25^. Racial, ethnic, and socioeconomic disparities reflect cumulative structural inequities which shape differential risk of SARS-CoV-2 infection, access to vaccination and acute care, and prevalence of underlying conditions. Borough-level variation may reflect geographic differences in socioeconomic composition, access to care, and neighborhood-level resources. Together, these patterns underscore that long COVID burden is concentrated among individuals and communities historically excluded from full access to preventive and care resources, and efforts to recover from the COVID-19 pandemic and support those most impacted should be equity-focused.

The strong gradient between long COVID severity and functional limitation and mental health outcomes is consistent with prior research. While health status prior to COVID-19 was confirmed as a confounding factor in this relationship, the elevated prevalence remained significant after covariate adjustment and has strong implications for the downstream impacts including workforce participation, caregiving capacity, and health service needs. These data also support the integration of standardized measurement instruments for disability and mental health into population health monitoring of chronic illnesses, including but not limited to long COVID^26^.

This study has several strengths. First, the large probability-based sample, with estimates representative of the target population of NYC adults with prior COVID-19, complements clinical research on long COVID by characterizing burden and functional outcomes at the community level. Second, the long COVID case definition aligns with criteria specifying a minimum duration of three months, inclusion of de novo symptoms and exacerbation of pre-existing conditions, and allowing for relapsing and remitting symptom patterns^1^. The multidomain symptom battery and validated disability and mental health measures represent an improvement over single-item long COVID questions and may inform future enhancements to surveillance questionnaires. Inclusion of patient-reported outcome measures capture the lived experience of long COVID that may not be visible in administrative data. Third, multilingual, mixed-mode data collection supports inclusion of populations often underrepresented in research.

Limitations warrant consideration. Some survey items captured retrospective data from the first four years of the pandemic. These data are subject to recall bias, including the number and timing of prior SARS-CoV-2 infections. While the complex survey design mitigates threats to external validity, all surveys are subject to selection and nonresponse bias. Our analysis of cross-sectional baseline data does not assess symptom duration or resolution beyond the case definition threshold; further analysis including follow-up surveys will address this limitation. The symptom list, while broad, may not capture the full spectrum of long COVID, and findings based on self-reported symptoms may be challenging to translate to interventions based on clinician-assessed diagnoses over patient-reported experience.

Findings from the baseline survey of the LONCOVID cohort have several implications for surveillance of long COVID in New York City. First, utilization of an established population-representative survey panel for recruitment increased diversity and representativeness of study participation. Second, the high rate of consent to longitudinal follow-up reflects strong interest in participating in long COVID research, despite societal fatigue around COVID-19^27^. Third, the substantial prevalence and disparities observed reinforce the need for equity-focused surveillance. Fourth, the multidomain symptom battery captured heterogeneity in symptom burden not typically assessed in routine population health surveys, reinforcing the importance of developing responsive measurement instruments for multisystem conditions such as long COVID. Finally, the baseline survey establishes a foundation for longitudinal follow-up in a large, well-characterized cohort, to assess symptom trajectories, recovery, and longer-term functional outcomes that are difficult to characterize using cross-sectional surveys.

## 5. Conclusion

In this large, probability-based survey of adult New Yorkers with prior SARS-CoV-2 infection, long COVID was common, frequently multisystemic, and strongly associated with functional limitation and adverse mental health outcomes among individuals reporting moderate or severe illness. Prevalence varied across sociodemographic and clinical characteristics, reflecting persistent inequities in exposure, health status, and access to care that have characterized the COVID-19 pandemic. These findings provide robust, citywide estimates of the burden and distribution of long COVID in a major urban U.S. population, establishing a benchmark for monitoring symptom trajectories, functional recovery, and longer-term health and social outcomes as the long-term consequences of the pandemic continue to unfold.

## 6. Tables and Figures

Note: Anxiety and Depression shown as adjusted Prevalence Ratio (aPR) and 95% CI based on score of 3 or greater on the GAD-2 and PHQ-2, respectively. Disability shown as adjusted mean ratio (aMR) and 95% CI of WHODAS-2 global score. Reference category for each model is no history of long COVID. Model 1: Unadjusted; Model 2: Adjusted for socio-demographic factors (age, gender, race/ethnicity, educational attainment, household poverty); Model 3: Adjusted for socio-demographic factors and COVID-19 history (year of first infection, number of infections, vaccination status); Model 4: Adjusted for socio-demographic factors, COVID-19 history, and health history (number of pre-existing chronic conditions and any pre-existing disability)

## Data Availability

Data for the present study are maintained by the New York City Department of Health and Mental Hygiene and are restricted access. Requests to access any agency data for research purposes should be directed to the New York City Department of Health and Mental Hygiene.

## 7. Acknowledgements

The authors would like to thank Sungwoo Lim and Stephanie Gonias for their contributions to this research and input on an earlier draft of this manuscript.

## 8. Author Contributions

Author contributions to this manuscript are as follows:

SEP – Conceptualization, Formal Analysis, Writing – original draft, Writing – review and editing

AL - Conceptualization, Writing – original draft, Writing – review and editing

JP – Validation, Writing – review and editing

