## Supplemental Tables and Figures for "Long-term Outcomes of New Yorkers with COVID-19 Study: Prevalence and functional outcomes of long COVID in a probability-based cohort of New York City residents"

Supplemental Information

### Table S-1: Self-reported clinical or laboratory evidence of prior COVID-19

|  | Unweighted % | Weighted % |
| --- | --- | --- |
| Positive PCR Test | 42.8 | 43.7 |
| Positive Rapid Test (No Positive PCR Test) | 40.0 | 38.5 |
| Positive Antibody Test (No Positive PCR or Rapid Test) | 4.1 | 3.7 |
| Healthcare Provider Suspected COVID-19 (No Positive PCR, Rapid, or Antibody Test) | 3.0 | 3.4 |
| Some Other Reason (No Clinical or Laboratory Evidence) | 10.0 | 10.6 |
| Weighted estimates are weighted to the target population of adult New York City Residents with prior confirmed or suspected COVID-19 per 2023 NYC Community Health Survey Data | | |

### Table S-2: Selected Characteristics of Participants who completed the Baseline Survey, stratified by Consent to follow-up in Longitudinal Cohort

|  | Overall | Enrolled | Did Not Enroll |  |
| --- | --- | --- | --- | --- |
|  | **N (%)** | **N (%)** | **N (%)** | **p-value** |
| **NYC overall** | 9840 (100.0%) | 9191 (100.0%) | 649 (100.0%) |  |
| **Age** |  |  |  |  |
| 18-24 | 255 (2.6%) | 239 (2.6%) | 16 (2.5%) | <0.001 |
| 25-44 | 4480 (45.8%) | 4289 (47.0%) | 191 (29.7%) |  |
| 45-64 | 3398 (34.8%) | 3187 (34.9%) | 211 (32.8%) |  |
| 65+ | 1644 (16.8%) | 1419 (15.5%) | 225 (35.0%) |  |
| **Gender** |  |  |  |  |
| Cisgender Woman | 6630 (67.8%) | 6193 (67.8%) | 437 (68.3%) | 0.800 |
| Cisgender Man | 3032 (31.0%) | 2835 (31.0%) | 197 (30.8%) |  |
| Transgender/Non-binary/Other | 118 (1.2%) | 112 (1.2%) | 6 (0.9%) |  |
| **Race/ethnicity** |  |  |  |  |
| White, non-Latino | 3665 (39.1%) | 3420 (39.1%) | 245 (39.6%) | 0.142 |
| Black, non-Latino | 1459 (15.6%) | 1348 (15.4%) | 111 (17.9%) |  |
| Latino | 2495 (26.6%) | 2354 (26.9%) | 141 (22.8%) |  |
| Asian/Pacific Islander, non-Latino | 1480 (15.8%) | 1380 (15.8%) | 100 (16.2%) |  |
| Other, non-Latino | 279 (3.0%) | 257 (2.9%) | 22 (3.6%) |  |
| **Marital Status** |  |  |  |  |
| Single | 3001 (32.3%) | 2827 (32.6%) | 174 (28.2%) | <0.001 |
| Married | 3976 (42.8%) | 3688 (42.6%) | 288 (46.6%) |  |
| Living with a partner but not married | 792 (8.5%) | 761 (8.8%) | 31 (5.0%) |  |
| Widowed | 376 (4.1%) | 321 (3.7%) | 55 (8.9%) |  |
| Divorced or separated | 1137 (12.3%) | 1067 (12.3%) | 70 (11.3%) |  |
| **Education** |  |  |  |  |
| High school or less | 2234 (22.8%) | 2042 (22.3%) | 192 (29.9%) | <0.001 |
| Some college or more | 7576 (77.2%) | 7126 (77.7%) | 450 (70.1%) |  |
| **Employment Status** |  |  |  |  |
| Employed for wages or salary or self-employed | 6350 (64.8%) | 6009 (65.6%) | 341 (53.0%) | <0.001 |
| Homemaker, student, or retired | 2164 (22.1%) | 1943 (21.2%) | 221 (34.3%) |  |
| Unemployed or unable to work | 1287 (13.1%) | 1205 (13.2%) | 82 (12.7%) |  |
| **Birth Country** |  |  |  |  |
| United States | 6631 (67.6%) | 6205 (67.7%) | 426 (66.3%) | 0.069 |
| Outside of the United States | 3179 (32.4%) | 2962 (32.3%) | 217 (33.8%) |  |
| **Insurance Status** |  |  |  |  |
| Private | 4293 (44.6%) | 4083 (45.4%) | 210 (33.7%) | <0.001 |
| Medicare or Medicaid | 4197 (43.6%) | 4367 (43.0%) | 330 (53.0%) |  |
| Other | 165 (1.7%) | 151 (1.7%) | 14 (2.3%) |  |
| None | 969 (10.1%) | 900 (10.0%) | 69 (11.1%) |  |
| **Borough** |  |  |  |  |
| Bronx | 1880 (19.1%) | 1758 (19.1%) | 112 (18.8%) | 0.193 |
| Brooklyn | 2854 (29.0%) | 2681 (29.2%) | 173 (26.7%) |  |
| Manhattan | 1814 (18.4%) | 1672 (18.2%) | 142 (21.9%) |  |
| Queens | 2450 (24.9%) | 2290 (24.9%) | 160 (24.7%) |  |
| Staten Island | 842 (8.6%) | 790 (8.6%) | 52 (8.0%) |  |
| **Neighborhood Poverty** |  |  |  |  |
| <10% below poverty (low poverty) | 2183 (22.9%) | 2029 (22.8%) | 154 (24.6%) | 0.717 |
| 10% to <20% below poverty (medium poverty) | 4143 (43.5%) | 3880 (43.6%) | 263 (42.1%) |  |
| 20% to <30% below poverty (high poverty) | 1823 (19.1%) | 1702 (19.1%) | 121 (19.4%) |  |
| ≥30% below poverty (very high poverty) | 1382 (14.5%) | 1295 (14.5%) | 87 (13.9%) |  |
| **COVID-19 Vaccination Status** |  |  |  |  |
| None | 748 (7.9%) | 702 (7.9%) | 46 (7.5%) | 0.054 |
| Primary Series | 1016 (10.7%) | 970 (10.9%) | 46 (7.5%) |  |
| 1 Booster | 2279 (23.9%) | 2131 (23.9%) | 148 (24.1%) |  |
| 2+ Boosters | 5478 (57.5%) | 5104 (57.3%) | 374 (60.9%) |  |
| **Year of first COVID-19 Infection** |  |  |  |  |
| 2020 | 2805 (28.6%) | 2623 (28.7%) | 182 (28.3%) | 0.008 |
| 2021 | 2763 (28.2%) | 2599 (28.4%) | 164 (25.5%) |  |
| 2022 | 2953 (30.2%) | 2767 (30.2%) | 186 (28.9%) |  |
| 2023-2024 | 1274 (13%) | 1163 (12.7%) | 111 (17.3%) |  |
| **Number of COVID-19 infections** |  |  |  |  |
| 1 | 4927 (54.1%) | 4561 (53.6%) | 366 (61.7%) | <0.001 |
| 2 | 2940 (32.3%) | 2768 (32.5%) | 172 (29.0%) |  |
| 3+ | 1243 (13.6%) | 1188 (14.0%) | 55 (9.3%) |  |
| **Number of pre-existing chronic conditions** |  |  |  |  |
| 0 | 4698 (49.5%) | 4423 (49.8%) | 275 (44.7%) | <0.001 |
| 1 | 2712 (28.6%) | 2553 (28.8%) | 159 (25.9%) |  |
| 2+ | 2079 (21.9%) | 1989 (21.4%) | 181 (29.4%) |  |
| **Pre-existing disability** |  |  |  |  |
| Yes | 2091 (21.8%) | 1935 (21.6%) | 156 (25.0%) | 0.046 |
| No | 7514 (78.2%) | 7045 (78.5%) | 469 (75.0%) |  |
| Data presented as unweighted counts and column percentages. P-values represent results of chi-square test. | | | | |

### Table S-3: Median number of symptoms reported by adults with a history of long COVID, New York City 2024

|  | Weighted Median (IQR) |
| --- | --- |
| All Symptoms | 6.8 (3.3 – 11.8) |
| Mild Symptoms | 0 (0.0 – 1.4) |
| Moderate Symptoms | 2.2 (0.6 – 4.5) |
| Severe or Very Severe Symptoms | 1.5 (0.0 – 5.1) |
| Estimates are weighted to the target population of adult New York City Residents with prior confirmed or suspected COVID-19 per 2023 NYC Community Health Survey Data. | |

### Table S-3: Severity of symptoms among adults with a history of long COVID, New York City 2024

|  | **Mild** | | **Moderate** | | **Severe** | | **Very Severe** | |
| --- | --- | --- | --- | --- | --- | --- | --- | --- |
|  | **%** | **95%CI** | **%** | **95%CI** | **%** | **95%CI** | **%** | **95%CI** |
| **Cardiopulmonary** |  |  |  |  |  |  |  |  |
| Chest Pain | 3.4 | (2.3 – 4.6) | 7.2 | (5.7 – 8.8) | 2.8 | (1.9 – 3.7) | 1.5 | (0.8 – 2.2) |
| Cough | 5.2 | (3.7 – 6.7) | 11.6 | (9.7 – 13.5) | 11.2 | (9.3 – 13.1) | 4.9 | (3.7 – 6.2) |
| Fatigue | 6.1 | (4.7 – 7.6) | 24.5 | (21.9 – 27.1) | 20.0 | (17.6 – 22.4) | 9.0 | (7.3 – 10.8) |
| Palpitations | 4.8 | (3.5 – 6.0) | 12.3 | (10.3 – 14.4) | 5.8 | (4.3 – 7.2) | 2.0 | (1.3 – 2.7) |
| POTS | 7.0 | (5.4 – 8.6) | 16.9 | (14.6 – 19.2) | 13.0 | (10.9 – 15.2) | 3.9 | (2.8 – 4.9) |
| Shortness of Breath | 7.3 | (5.7 – 8.8) | 17.3 | (15.1 – 19.5) | 9.7 | (8.0 – 11.4) | 3.9 | (2.7 – 5.0) |
| **Neurological** |  |  |  |  |  |  |  |  |
| Difficulty Concentrating | 6.3 | (4.9 – 7.8) | 17.3 | (15.1 – 19.6) | 13.7 | (11.6 – 15.7) | 5.2 | (3.9 – 6.5) |
| Dizziness/Vertigo | 5.0 | (3.8 – 6.2) | 12.5 | (10.6 – 14.4) | 8.5 | (6.9 – 10.2) | 4.4 | (3.1 – 5.6) |
| Problems with Memory | 11.1 | (9.1 – 13.1) | 21.5 | (19.1 – 23.8) | 11.7 | (9.8 – 13.6) | 5.5 | (4.1 – 6.9) |
| Numbness/Tingling | 4.4 | (3.1 – 5.7) | 10.9 | (8.9 – 12.8) | 7.9 | (6.4 – 9.5) | 2.6 | (1.7 – 3.4) |
| Loss of taste or smell | 4.0 | (2.9 – 5.0) | 9.5 | (7.7 – 11.3) | 10.7 | (8.8 – 12.7) | 8.7 | (7.1 – 10.4) |
| Tinnitus | 5.4 | (3.8 – 6.9) | 7.9 | (6.4 – 9.3) | 5.9 | (4.4 – 7.4) | 2.5 | (1.6 – 3.4) |
| **Musculoskeletal** |  |  |  |  |  |  |  |  |
| Muscle Aches | 5.6 | (4.0 – 7.3) | 16.8 | (14.5 – 19.0) | 12.8 | (10.9 – 14.7) | 5.4 | (4.0 – 6.7) |
| Chills | 3.4 | (2.1 – 4.7) | 8.7 | (7.0 – 10.4) | 3.9 | (2.9 – 5.0) | 2.2 | (1.3 – 3.1) |
| Joint Pain, Redness, Swelling, or Stiffness | 3.4 | (2.4 – 4.5) | 15.2 | (13.0 – 17.3) | 12.3 | (10.5 – 14.2) | 5.9 | (4.4 – 7.4) |
| Decreased Range of Motion | 1.9 | (0.9 – 2.8) | 4.9 | (3.8 – 6.1) | 3.4 | (2.4 – 4.4) | 1.7 | (0.9 – 2.4) |
| Muscle Weakness | 5.9 | (4.3 – 7.5) | 13.2 | (11.2 – 15.2) | 8.5 | (6.9 – 10.2) | 4.1 | (2.9 – 5.3) |
| **Gastrointestinal** |  |  |  |  |  |  |  |  |
| Constipation | 2.2 | (1.3 – 3.1) | 6.3 | (5.0 – 7.6) | 3.9 | (2.8 – 5.0) | 1.8 | (0.9 – 2.8) |
| Diarrhea | 4.2 | (2.9 – 5.5) | 6.6 | (5.2 – 8.1) | 3.8 | (2.8 – 4.8) | 1.4 | (0.6 – 2.1) |
| Nausea | 1.7 | (0.9 – 2.5) | 4.7 | (3.5 – 5.8) | 3.3 | (2.3 – 4.3) | *1.0 | (0.3 – 1.7) |
| Abdominal Pain | 2.9 | (1.8 – 4.1) | 7.3 | (5.7 – 8.8) | 5.2 | (3.8 – 6.6) | 2.0 | (1.1 – 2.8) |
| Frequent Urination or Nighttime Urination | 3.4 | (2.3 – 4.4) | 12.5 | (10.5 – 14.5) | 9.5 | (7.7 – 11.3) | 3.5 | (2.4 – 4.5) |
| **Psychiatric** |  |  |  |  |  |  |  |  |
| Anxiety | 5.2 | (3.9 – 6.5) | 14.1 | (12.0 – 16.3) | 13.9 | (11.9 – 16.0) | 8.4 | (6.7 – 10.0) |
| Difficulty Paying Attention | 3.7 | (2.6 – 4.8) | 14.6 | (12.5 – 16.6) | 11.4 | (9.5 – 13.3) | 5.6 | (4.1 – 7.1) |
| Depression | 2.5 | (1.7 – 3.4) | 10.7 | (8.9 – 12.6) | 10.6 | (8.6 – 12.5) | 6.3 | (4.8 – 7.7) |
| Difficulty Falling or Staying Asleep | 3.2 | (2.1 – 4.3) | 14.1 | (12.1 – 16.1) | 17.5 | (15.1 – 19.8) | 8.7 | (7.1 – 10.3) |
| **Other** |  |  |  |  |  |  |  |  |
| Hair loss, thinning, or change in texture | 3.0 | (2.0 – 3.9) | 10.6 | (8.8 – 12.4) | 8.6 | (7.1 – 10.1) | 3.7 | (2.6 – 4.7) |
| Menstrual Changes | 1.8 | (1.0 – 2.5) | 5.3 | (4.0 – 6.5) | 3.6 | (2.6 – 4.5) | 2.3 | (1.4 – 3.2) |
| Rashes | 2.3 | (1.4 – 3.1) | 5.2 | (3.9 – 6.6) | 3.8 | (2.6 – 4.9) | 1.2 | (0.6 – 1.7) |
| Sexual Dysfunction | 1.7 | (0.9 – 2.5) | 4.8 | (3.5 – 6.1) | 6.0 | (4.5 – 7.4) | 3.3 | (2.1 – 4.5) |
| Estimates are weighted to the target population of adult New York City Residents with prior confirmed or suspected COVID-19 per 2023 NYC Community Health Survey Data.  * Estimate should be interpreted with caution due to large Relative Standard Error | | | | | | | | |

### Table S-4: Association of Long COVID with Mental Health and Disability among Adults with a history of COVID-19, New York City 2024

| Outcome | Long COVID Severity | Model 1 | | Model 2 | | Model 3 | | Model 4 | |
| --- | --- | --- | --- | --- | --- | --- | --- | --- | --- |
|  |  | **Ratio** | **95%CI** | **Ratio** | **95%CI** | **Ratio** | **95%CI** | **Ratio** | **95%CI** |
| Probable  Anxiety | None |  | ref |  | ref |  | ref |  | ref |
|  | Mild | 0.9 | (0.6 - 1.2) | 0.8 | (0.5 - 1.2) | 0.8 | (0.5 - 1.2) | 0.8 | (0.5 - 1.3) |
|  | Moderate | 2.0 | (1.7 - 2.4) | 1.8 | (1.5 - 2.2) | 1.8 | (1.5 - 2.1) | 1.6 | (1.3 - 1.9) |
|  | Severe | 3.4 | (2.9 - 4.1) | 3.1 | (2.6 - 3.8) | 2.9 | (2.3 - 3.6) | 2.3 | (1.8 - 2.9) |
| Probable  Depression | None |  | ref |  | ref |  | ref |  | ref |
|  | Mild | 0.7 | (0.4 - 1.0) | 0.6 | (0.4 - 1.0) | 0.6 | (0.3 - 1.0) | 0.6 | (0.3 - 1.0) |
|  | Moderate | 1.8 | (1.5 - 2.2) | 1.7 | (1.4 - 2.1) | 1.6 | (1.3 - 2.0) | 1.4 | (1.1 - 1.7) |
|  | Severe | 3.7 | (3.0 - 4.5) | 3.4 | (2.8 - 4.2) | 3.1 | (2.4 - 3.9) | 2.3 | (1.7 - 3.0) |
| WHODAS-2  Global Score | None |  | ref |  | ref |  | ref |  | ref |
|  | Mild | 1.0 | (0.8 - 1.3) | 0.9 | (0.7 - 1.2) | 0.9 | (0.7 - 1.1) | 0.9 | (0.7 - 1.1) |
|  | Moderate | 2.3 | (2.1 - 2.6) | 2.2 | (2.0 - 2.5) | 2.1 | (1.9 - 2.3) | 1.9 | (1.7 - 2.1) |
|  | Severe | 4.4 | (3.9 - 4.9) | 4.2 | (3.7 - 4.6) | 4.0 | (3.5 - 4.6) | 3.5 | (3.0 - 4.0) |
| Model 1: Unadjusted  Model 2: Adjusted for socio-demographic characteristics  Model 3: Adjusted for socio-demographic characteristics and COVID-19 History  Model 4: Adjusted for socio-demographic characteristics, COVID-19 History, and pre-existing conditions  Estimates for binary outcomes (Depression, Anxiety) shown as adjusted prevalence ratios from modified Poisson regression models. Estimates for continuous outcomes (WHODAS-2 Global Score) shown as adjusted mean ratios as the ratio of marginal mean estimates from linear regression models. Regression models were fit with no long COVID symptoms as the referent group, weighted to the target population of adult New York City Residents with prior confirmed or suspected COVID-19 per 2023 NYC Community Health Survey Data. | | | | | | | | | |

### Figure S-1: Domains included on the baseline survey of the Long-term Outcomes of New Yorkers with COVID-19 Study

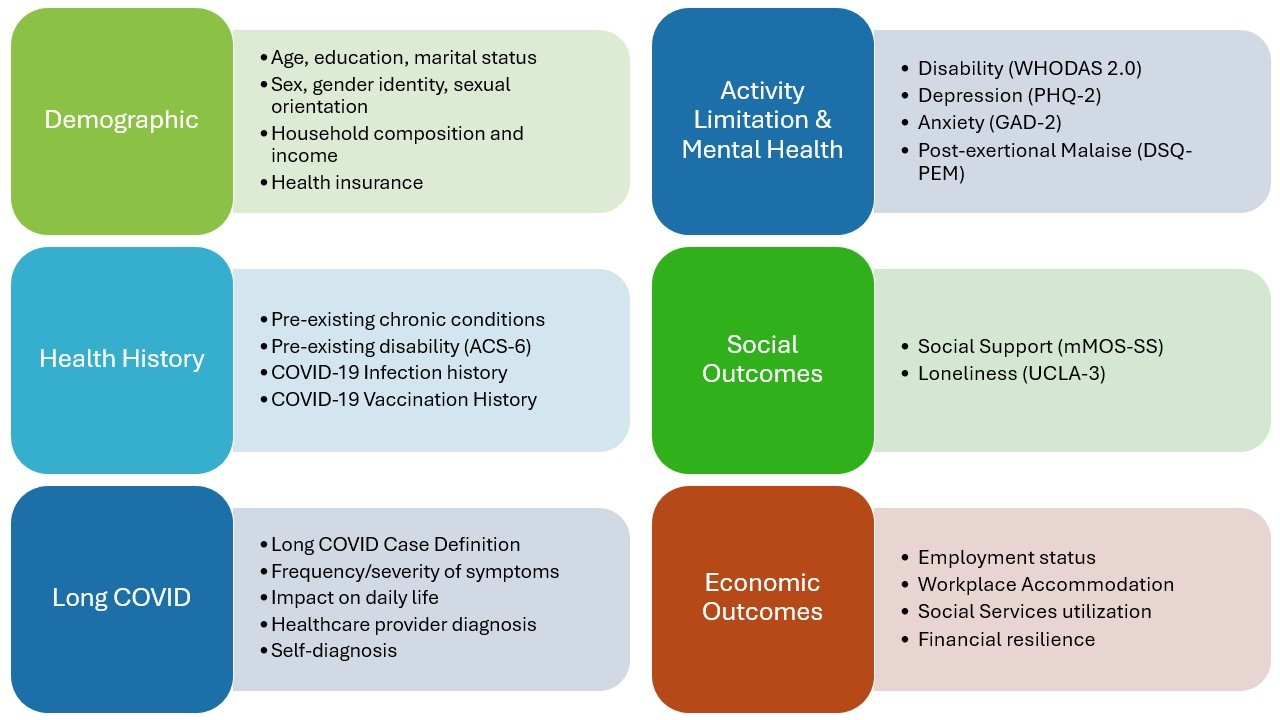

### Figure S-2: Correlation of long COVID symptoms among adults with a history of long COVID, New York City 2024

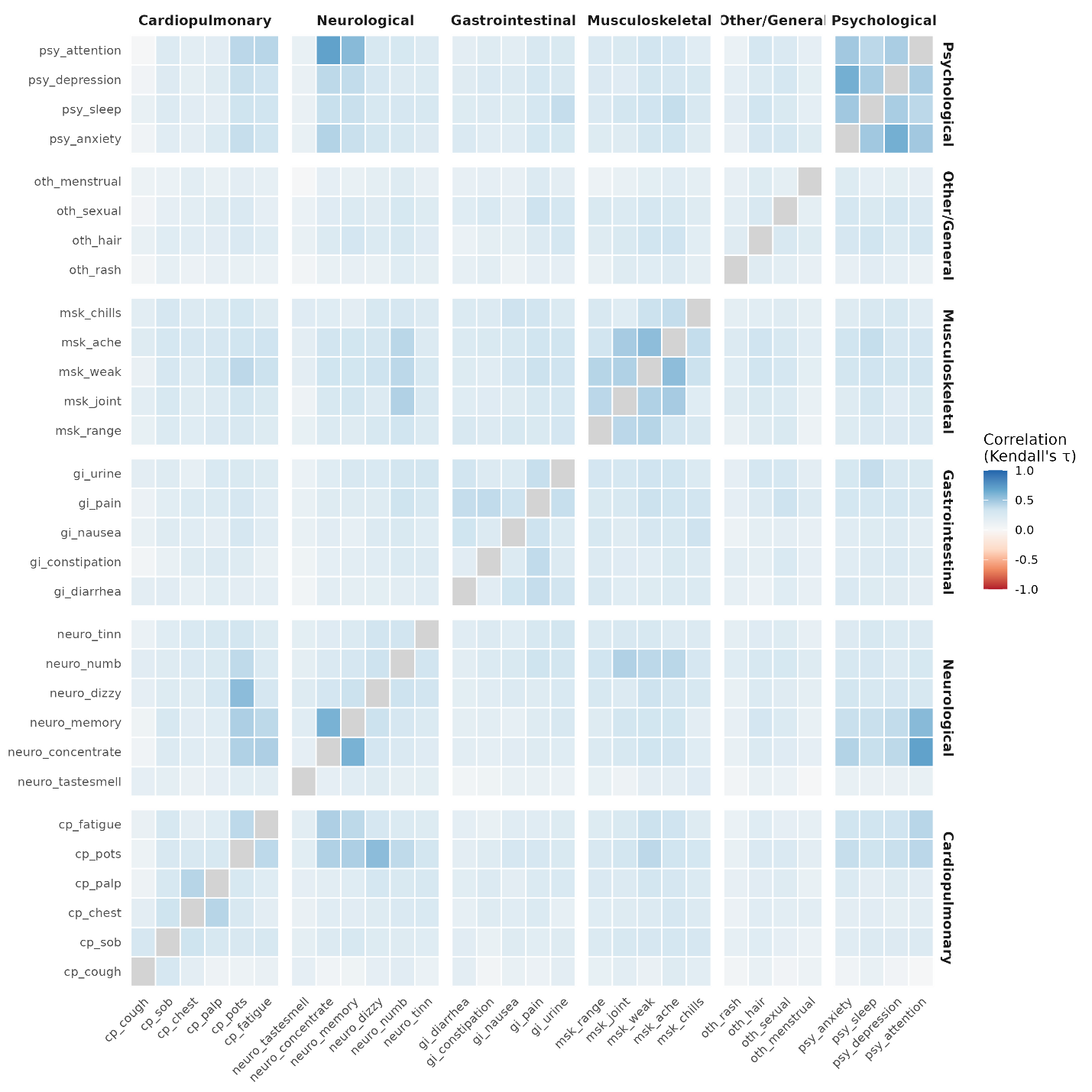

Coefficients shown as Kendall’s tau, weighted to the target population of adult NYC residents with prior COVID-19
